# Effectiveness of typhoid conjugate vaccine among children after national introduction in Malawi: a test-negative design study

**DOI:** 10.64898/2026.12.09.26370017

**Authors:** Priyanka D. Patel, Amanda J. Driscoll, Yuanyuan Liang, James E. Meiring, James Jafali, Latif Ndeketa, Marc Y. R. Henrion, Grieves D. Mang’anda, Felistas Mwakiseghile, Richard Wachepa, Shrimati Datta, Neil French, Melita A. Gordon, Kathleen M. Neuzil, Matthew B. Laurens

## Abstract

**Background:** While randomised trials demonstrate high typhoid conjugate vaccine (TCV) efficacy, post-introduction effectiveness estimates remain limited, particularly in sub-Saharan Africa. Malawi introduced TYPHIBEV TCV nationally in May 2023 through catch-up and routine immunisation. We estimated the effectiveness of a single dose against blood-culture-confirmed typhoid.

**Methods:** We conducted a test-negative case-control study nested within a prospective facility-based surveillance in Blantyre. Children aged 9 months to <15 years at campaign start who presented with fever between 22 June 2023 and 29 May 2025 were included. Cases were blood-culture-positive for *Salmonella* Typhi; controls were culture-negative for *S.* Typhi. Vaccine effectiveness (VE) was estimated as (1–odds ratio) × 100% using two participant-based samples (TND-A and TND-B) and one specimen-based sample (TND-C). Primary analyses combined documented and caregiver-reported vaccination; sensitivity analyses required documentation of vaccination.

**Findings:** Overall, 2,998 children contributed 3,067 specimens; 37 (1·2%) were *S*. Typhi-positive. Vaccination coverage was lower among cases than controls (27·0% vs 47·3%). In the primary specimen-based analysis, VE was 58·8% (95% CI 14·5–80·1) and remained similar after adjustment (59·3%, 95% CI 15·5–80·4). Estimates were consistent across primary participant-based analyses (58·5%, 95% CI 13·9-80·0 for TND-A; 58·5%, 95% CI 14·0-80·0 for TND-B). In sensitivity analyses restricted to documented vaccination, VE was 79·5% (95% CI 32·2–93·8). TCV was not associated with bacteraemia caused by pathogens other than *S*. Typhi.

**Interpretation:** A single TCV dose protected against culture-confirmed typhoid under programmatic conditions, supporting continued TCV introduction and routine post-introduction monitoring in high-burden settings.

**Funding:** Gates Foundation (INV-030857)

**Research in context:** *Evidence before this study:* We searched PubMed for articles published from Jan 1, 2000, to June 30, 2026, using the terms “typhoid conjugate vaccine”, “TCV effectiveness” and “test-negative design” with no language restrictions. Randomised controlled trials of Typbar-TCV in children ≥9 months Nepal, Malawi, and Bangladesh have shown high efficacy, ranging from 79% to 85%. Post-licensure evaluations have confirmed high programmatic effectiveness: 95% in children 9 months to 10 years of age in an outbreak response in Hyderabad, Pakistan; 72% in children 9 months to 15 years of age in Karachi, Pakistan; 84% in a mass campaign of children 9 months to 14 years of age in Navi Mumbai, India; and 75–84% in children 9 months to 15 years of age in an outbreak response in Harare, Zimbabwe. TYPHIBEV TCV was prequalified by the World Health Organization in 2020 based on non-inferior immunogenicity compared to Typbar-TCV and has demonstrated 89% post-introduction effectiveness in children 15 months to 15 years of age in Nepal. The test-negative design (TND) has been validated for TCV evaluation using randomised trial data from Malawi and Bangladesh. By restricting analyses to patients with febrile illness who seek care at surveillance facilities, the TND reduces bias from healthcare-seeking behaviour and enables efficient use of routine surveillance platforms. However, data on TCV effectiveness in sub-Saharan Africa remains limited.

*Added value of this study:* We evaluated the programmatic effectiveness of a single TCV dose in Malawi over 24 months after a nationwide integrated catch-up campaign that vaccinated children aged 9 months to <15 years, with subsequent introduction into the routine immunisation programme. Using a TND embedded within prospective facility-based surveillance, we estimated vaccine effectiveness against blood culture–confirmed *S*. Typhi in children who were aged 9 months to <15 years at the time of the campaign. To our knowledge, this is the first published effectiveness estimate following routine TCV introduction of TYPHIBEV in sub-Saharan Africa.

*Implications of all the available evidence:* These findings support the programmatic effectiveness of TCVs in African settings with high transmission intensity in a setting where AMR is common and demonstrate TND utility for programmatic evaluation using existing surveillance. Together with evidence from Asia and Zimbabwe, our results strengthen the case for TCV introduction in high-burden settings and the importance of routine post-introduction monitoring to inform vaccine policy, guide outbreak response, and track vaccine performance against evolving *S*. Typhi lineages.

## Background

Typhoid fever, an invasive bacterial disease caused by *Salmonella enterica* serovar Typhi (*S*. Typhi), was responsible for an estimated 6·17 million cases and 72,000 deaths globally in 2023. ^1^ Clinical manifestations are non-specific, and confirmation relies primarily on blood culture, which has an estimated sensitivity of 60% ^2^ and is not uniformly available in low- and middle-income countries where typhoid remains endemic. ^3^ Diagnostic challenges can result in inappropriate management and delayed treatment, increasing the risk of complications and death. ^4^

Typhoid prevention and control require an integrated approach that includes improvements in water, sanitation and hygiene (WASH), food safety, and vaccination. In 2018, the World Health Organization (WHO) recommended programmatic use of typhoid conjugate vaccines (TCVs) for typhoid control in countries with a high burden of disease or high levels of antimicrobial resistance (AMR), alongside other typhoid control measures. ^5^ TCVs consist of the Vi capsular polysaccharide conjugated to a carrier protein, enabling use in young children and inducing longer-lasting immune responses than unconjugated Vi polysaccharide vaccines. At the time of the WHO recommendation, Typbar-TCV was the only prequalified TCV. ^5^ Subsequent randomised controlled trials of Typbar-TCV conducted in Nepal, Malawi and Bangladesh demonstrated high efficacy against blood culture-confirmed typhoid fever among children aged ≥9 months, with upper age limits varying across trials, with efficacy ranging from 79% to 85% after 18-24 months of follow up. ^6–8^ TYPHIBEV TCV was prequalified in 2020 based on demonstration of non-inferior immunogenicity to Typbar-TCV. ^9–11^

In May 2023, Malawi introduced TCV, implementing a nationwide integrated catch-up campaign using TYPHIBEV TCV and targeting children aged 9 months to <15 years. Following the campaign, TCV was introduced into the routine immunisation programme at 9 months of age. Although post-introduction effectiveness of TYPHIBEV has been demonstrated in Nepal ^12^, evidence on its effectiveness under routine programmatic conditions in sub-Saharan Africa remains limited. The test-negative design (TND), evaluated using TCV trial data from Malawi and Bangladesh ^13,14^, offers an efficient approach to estimating vaccine effectiveness within existing febrile illness surveillance systems. We therefore conducted a prospective facility-based TND study embedded within a routine surveillance platform in Blantyre, Malawi, to estimate the vaccine effectiveness (VE) of a single dose of TYPHIBEV against blood culture-confirmed typhoid fever among vaccine-eligible children during the first 24 months after vaccine introduction.

## Methods

### Study design and setting

We conducted a prospective, facility-based TND study nested within the Measuring the Effectiveness and Impact of Typhoid Vaccine Introduction in Malawi (MITIMA) surveillance platform. The analytic period spanned 22 June 2023 to 29 May 2025, beginning four weeks after the national campaign and mop up period (15-24 May 2023) to allow for vaccine-induced immunity and disease incubation. Surveillance was conducted at four facilities serving Ndirande and Zingwangwa townships of Blantyre: three primary health centres (Ndirande, Zingwangwa, and Gateway Clinic) and Queen Elizabeth Central Hospital, a tertiary referral centre.

### Participants

Eligible children were aged ≥9 months and <15 years on the first day of the campaign (15 May 2023), resident in Ndirande or Zingwangwa, and had at least one blood culture specimen collected. Age on the first day of the campaign was calculated from date of birth, or from self-reported age at screening where date of birth was unavailable. Participants were enrolled if they presented with measured fever ≥38°C, or a history of fever ≥72 h, or hospitalisation with fever of any duration.

Written informed consent was obtained from parents or guardians and written assent from children aged 8 to <18 years.

### Case and control definitions

A case was defined as an age-eligible child with at least one blood culture positive for *S*. Typhi; whereas a control was an age-eligible child with a blood culture negative for *S*. Typhi. Because some children had multiple febrile episodes requiring blood culture collection during the study, we conducted three complementary analyses (TND-A, B and C) to mitigate potential biases inherent in any single approach and to collectively inform a plausible range for VE estimates. ^13^ TND-A and TND-B were participant-based analytic samples where cases were participants with at least one typhoid-positive blood culture during the study period. A typhoid-positive blood culture occurring at least 7 days following the prior typhoid-positive blood culture was considered a new episode. In TND-A, controls were participants with at least one episode of non-typhoid febrile illness, including those who might have tested positive for typhoid at another time within the study period. In TND-B, controls were participants with at least one episode of non-typhoid febrile illness and no typhoid-positive blood culture at any time during the study period, either before or after testing negative for *S*. Typhi. In TND-C, the unit of analysis was the blood culture specimen, with cases defined as typhoid-positive specimens and controls defined as typhoid-negative specimens.

### Procedures and ascertainment of vaccination status

Study clinicians recorded clinical history, prior and current antibiotic use, and TCV vaccination history in electronic case report forms, and participants were managed per Malawi national standard treatment guidelines. Blood was collected for culture at enrolment; *S*. Typhi isolates were identified by standard microbiological methods. Children with *S*. Typhi or other clinically significant bloodstream infections were contacted to ensure appropriate therapy was administered and recontacted every 2 weeks until symptom resolution. A new illness episode was defined by laboratory-confirmed *S.* Typhi occurring after complete clinical recovery and at least seven days following the previous typhoid episode.

Vaccination history was ascertained at enrolment, before availability of blood culture results. Documentary evidence of vaccination from the health passport and/or vaccination card was considered the gold standard, regardless of parental recall. The absence of documented evidence was not taken as proof of non-vaccination, because it is common for documents to be forgotten or mislaid. Where parents positively said vaccination had occurred, this was recorded as a caregiver-recall vaccination. In the primary analysis, a child was classified as vaccinated if vaccination was either documented in the child’s health passport or reported by the caregiver and classified as unvaccinated if the parent reported no vaccination and there was no documentary evidence of vaccination. Children with unknown vaccination status, and those with incomplete age information for whom eligibility at campaign start could not be determined, were excluded from the primary analysis.

### Outcomes

The primary outcome was blood culture–confirmed typhoid fever in children aged 9 months to <15 years at the start of the campaign. The primary estimand was VE of a single dose of TCV against this outcome.

### Statistical analysis

The analytic approach used to estimate VE has been previously published. ^13,15^ In each of the three TND samples, VE against blood culture-confirmed typhoid fever was estimated as (1 - odds ratio) x 100%, where the odds ratio (OR) represents the relative odds of TCV vaccination in cases compared to controls. Adjusted analyses controlled for age at campaign start, sex, surveillance site, and time interval between campaign and blood culture specimen collection. The Woolf approximation method was used to compute 95% confidence intervals (CIs) for the ORs. For the specimen-based analysis (TND-C), which used all available blood cultures, generalised linear mixed-effects models with a participant-specific random intercept were fitted to account for repeated specimens from the same child.

### Primary analysis

The primary exposure definition classified children as vaccinated based on either documented vaccination or caregiver report. The primary analysis was restricted to children who were at least 9 months of age at campaign start and evaluated VE using three complementary TND analytic samples.

### Sensitivity analyses of the primary aim

Two pre-specified sensitivity analyses were conducted using the specimen-based sample (TND-C). The first analysis excluded vaccinated children with caregiver report only and retained reported-unvaccinated children. The second expanded the eligible population to include children who became age-eligible after the campaign and subsequently had the opportunity to be vaccinated through routine immunisation.

### Subgroup and negative control analyses

Pre-specified subgroup analyses were conducted using the specimen-based sample to estimate VE by age at campaign start (<5 vs ≥5 years), after collapsing sparse strata as pre-specified, sex, site of enrolment, and time between the campaign and blood culture collection (<1 vs. ≥1 years). Effect modification was assessed by including an interaction term between vaccination status and each subgroup variable. As a negative-control analysis, we also assessed the association between TCV and bacteraemia caused by pathogens other than *S*. Typhi, for which no protective effect of TCV was expected.

### Sample size

The target sample size was calculated using a one-sided Fisher’s exact test with a significance level of 2·5%, 80% power, an anticipated VE 80%, and at least three controls per case. Depending on the anticipated vaccination coverage among controls, which ranged from 20% to 90%, the required number of cases ranged from 20 to 61 (Table S1). All eligible cases and controls were included in the analyses. Analyses were performed using Stata/SE, version 19 (StataCorp, College Station, TX, USA).

### Ethics

The study received approval from the Malawi National Health Sciences Research Committee, the University of Liverpool Ethics Review Board, and the University of Maryland, Baltimore Institutional Review Board (HP-00100818). All procedures adhered to the Declaration of Helsinki, Good Clinical Practice guidelines, and underwent internal and external quality monitoring.

## Results

### Study Population and Baseline Characteristics

Between 22 June 2023 and 29 May 2025, 2,998 unique children were enrolled and met inclusion criteria for the primary analysis, contributing 3,067 blood culture specimens (Figure 1). Most children (2,930; 97·7%) contributed a single specimen, 67 (2·2%) contributed two specimens and one (0·03%) contributed three specimens from distinct illness episodes. Among the 2·3% (68/2,998) participants with more than one blood culture, only two changed case status between episodes; these two individuals were classified as both cases and controls in the TND-A and TND-C samples but as cases only in the TND-B sample. Overall, 37 (1·2%) specimens were positive for *S*. Typhi, and a further 23 grew a different, non-contaminant organism. Baseline characteristics for the TND-C (specimen-based) sample are shown in table 1. More than half (1,869/3,067; 60·9%) of specimens were collected within one year of the campaign. Cases were older than controls (mean age 6·0 years [SD 3·6] vs. 4·5 years [3·6]; p=0·01), and a higher proportion of case specimens were from children aged ≥5 years (20 of 37 [54·1%] vs. 979 of 3,030 [32·3%] of control specimens; p=0·01). The distributions of sex, site, and time since campaign did not differ significantly between cases and controls.

**Figure 1:**
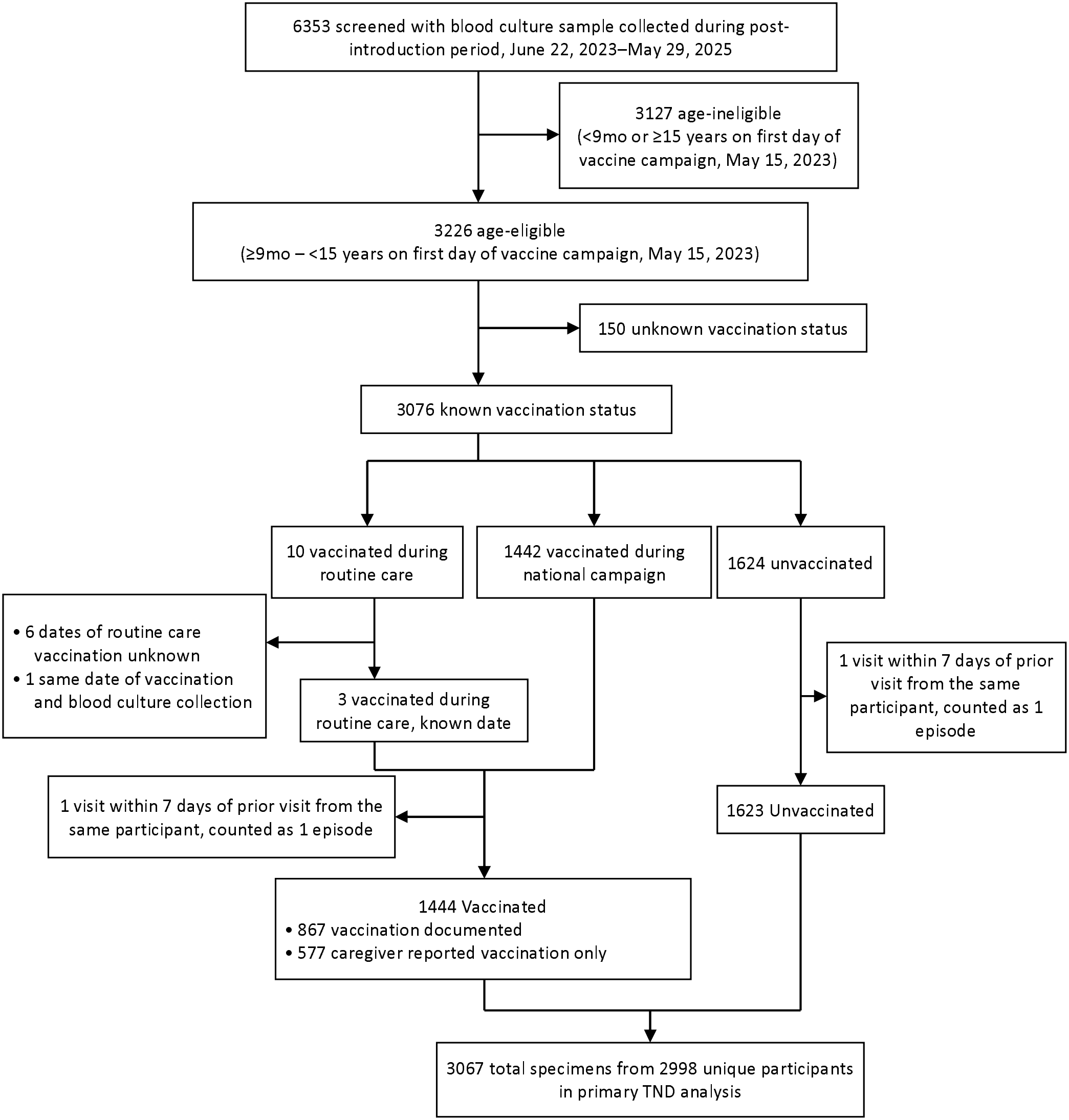
Study flow diagram, specimen-level analysis

**Table 1:** Baseline characteristics (specimen-based sample, TND-C)

|  | **Controls (N=3,030)** | **Cases (N=37)** | **p value** |
|---|---|---|---|
| **Age at time of campaign, years — mean (SD)** | 4·5 (3·6) | 6·0 (3·6) | **0·01<sup>1</sup>** |
|  | **n (%)** | **n (%)** |  |
| **Age group** |  |  | 0·05<sup>2</sup> |
| **<2 years** | 948 (31·3) | 8 (21·6) |  |
| **2 to <5 years** | 1,103 (36·4) | 9 (24·3) |  |
| **5 to <9 years** | 516 (17·0) | 11 (29·7) |  |
| **9 to <15 years** | 463 (15·3) | 9 (24·3) |  |
| **Age ≥5 years** | 979 (32·3) | 20 (54·1) | **0·01<sup>2</sup>** |
| **Sex** |  |  |  |
| **Female** | 1,512 (49·9) | 19 (51·4) | 0·99<sup>2</sup> |
| **Male** | 1,518 (50·1) | 18 (48·6) |  |
| **Site** |  |  | 0·25<sup>2</sup> |
| **Ndirande** | 2,183 (72·0) | 23 (62·2) |  |
| **Zingwangwa** | 847 (28·0) | 14 (37·8) |  |
| **Time interval between campaign and blood culture** |  |  | 0·72<sup>2</sup> |
| **< 1 year** | 1,848 (61·0) | 21 (56·8) |  |
| **≥1 year** | 1,182 (39·0) | 16 (43·2) |  |
| **Vaccination status** |  |  |  |
| **TCV vaccinated (documented or reported)** | 1,434 (47·3) | 10 (27·0) | **0·02<sup>2</sup>** |
| **TCV vaccinated (documented)<sup>4</sup>** | 864 (35·1) | 3 (10·0) | **0·003<sup>3</sup>** |
| **Source of vaccination information** |  |  | **0·01<sup>3</sup>** |
| **Documented (medical record)** | 864 (28·5) | 3 (8·1) |  |
| **Caregiver-reported only** | 570 (18·8) | 7 (18·9) |  |
| **Unvaccinated** | 1,596 (52·7) | 27 (73·0) |  |

Data are n (%) unless otherwise stated; <sup>1</sup>p values from Mann-Whitney U test; <sup>2</sup>p values from χ<sup>2</sup> test with continuity correction; <sup>3</sup>p values from Fisher’s exact test
Age calculated at campaign start (15 May 2023).
TCV=typhoid conjugate vaccine.
<sup>4</sup>Percentages for TCV vaccinated (documented) are calculated as the proportion of specimens from children with documented vaccination out of specimens from all children with documented vaccination and unvaccinated children, i.e., caregiver-reported vaccinations without documentation are excluded from that denominator.

Vaccination coverage (reported or documented) was lower among individuals with *S*. Typhi-positive blood cultures than those with *S*. Typhi negative blood cultures (10 of 37 [27·0%] vs. 1,434 of 3,030 [47·3%]; p=0·02), and documented coverage in particular was lower among cases (3 of 37 [8·1%] cases vs. 864 of 3,030 [28·5%] controls). Baseline characteristics for the TND-A and TND-B samples are shown in Tables S2 and S3, respectively.

### Primary Vaccine Effectiveness

The three prespecified analytic samples yielded consistent estimates of protection against culture-confirmed typhoid (Table 2). In the specimen-based analysis (TND-C), a single TCV dose was associated with a 58·8% lower odds of typhoid (VE 58·8%, 95% CI 14·5%-80·1%; p=0·014). The participant-based samples gave nearly identical results (TND-A VE 58·5%, 95% CI 13·9%-80·0%, p=0·015; TND-B VE 58·5%, 14·0%-80·0%, p=0·015). In an adjusted TND-C sample analysis, controlling for age at campaign start, sex, surveillance site, and time interval between campaign and blood culture specimen collection, the result was unchanged (VE 59·3%, 95% CI 15·5%-80·4%, p=0 ·016).

**Table 2:** Vaccine effectiveness of a single dose of TCV against blood culture–confirmed typhoid.

|  | **Vaccinated cases /<br>total cases** | **Vaccinated controls /<br>total controls** | **Vaccine effectiveness (%)<br>(95% CI)** |
|---|---|---|---|
| **Primary exposure: documented or caregiver-reported vaccination** |  |  |  |
| TND-A (participant-based) | 10/37 | 1,397/2,963 | **58·5 (13·9–80·0)** |
| TND-B (participant-based) | 10/37 | 1,397/2,961 | **58·5 (14·0–80·0)** |
| TND-C (specimen-based) | 10/37 | 1,434/3,030 | **58·8 (14·5–80·1)** |
| TND-C, adjusted* | — | — | **59·3 (15·5–80·4)** |
| **Sensitivity: documented vaccination only** |  |  |  |
| TND-C (specimen-based) | 3/30 | 864/2,460 | **79·5 (32·2–93·8)** |
| TND-C, adjusted* | — | — | **79·4 (31·6–93·8)** |

*Vaccine effectiveness = (1 – odds ratio) × 100%. Confidence intervals from the Woolf method (participant-based samples) or generalised linear mixed models with a participant-level random intercept (specimen-based samples). \*Adjusted for age (< / ≥5 years), sex, site, and time interval between campaign and blood culture specimen collection (< / ≥1 year). TND-A includes all participants; TND-B censors participants ever positive for typhoid from the control group; TND-C uses all specimens.*

### Sensitivity Analysis restricted to documented vaccination

Similar proportions of case and control samples were from individuals with caregiver-reported vaccination without accompanying documentation (7/37 cases [18·9%] and 570/3,030 controls [18·8%]). When these samples were excluded, i.e., when documentation of vaccination was required to be classified as vaccinated, VE increased to 79·5% (95% CI 32·2-93·8; p=0·0041) in the TND-C unadjusted analysis and remained similar after adjustment (adjusted VE 79·4%; 95% CI 31·6-93·8; p=0·015; Table 2).

### Sensitivity analysis including children who became age-eligible after the campaign

A sensitivity analysis including children who became age-eligible after the campaign added 852 control specimens and five case specimens to the TND-C sample, for a total of 3,882 control specimens and 42 case specimens (Figure S1, Table S4). The estimated unadjusted VE was 54·8% (95% CI 9·8-77·3) and adjusted VE was 56·3% (95% CI 12·0-78·3). When documentation of vaccination was required to be classified as vaccinated, VE increased to 74·9% (95% CI 28·8-91·2) and was similar in the adjusted model (adjusted VE 74·7%, 95% CI 27·4-91·2).

### Subgroup analyses

Stratum-specific VE estimates for age, sex, study site, and time interval from campaign to blood culture collection are shown in Table 3. Point estimates ranged from 18·7% to 86·1% across the eight strata, but the confidence intervals for the interaction ORs were wide and, with one exception, included the null. There was no evidence that VE varied by age, study site, or interval from campaign to blood culture (all interaction p values ≥ 0·34). VE appeared higher among males than females, with nominal evidence of effect modification by sex (interaction OR 5·87, 95% CI 1·04-33·26; p = 0·046) However, this estimate was based on small numbers and was imprecise. When all four subgroup variables and their corresponding vaccination interaction terms were included in a single model, the evidence for interaction by sex remained similar (p=0·055, Table 4). Among the 19 female cases, eight were vaccinated (3 with documentation); among 18 male cases, two were vaccinated (0 with documentation). Baseline characteristics comparing males and females are shown in Table S5. Given the small number of cases (37 overall), the subgroup analyses are susceptible to small sample bias and should be considered exploratory. The findings do not allow reliable conclusions regarding potential effect modification.

**Table 3:** Subgroup-specific typhoid conjugate vaccine effectiveness, by age, sex, site, and blood-culture interval.

| **Subgroup** | **Stratum** | **VE (%)**<br>**(95% CI)** | **Interaction OR**<br>**(95% CI)**<sup>a</sup> | **Interaction p-value** |
|---|---|---|---|---|
| **Age at time of campaign** | <5 years | 52·2 (−36·2 – 83·2) | Reference | — |
|  | ≥5 years | 65·2 (3·5 – 87·5) | 0·73 (0·17 – 3·14) | 0·67 |
| **Sex** | Male | 86·1 (39·5 – 96·8) | Reference | — |
|  | Female | 18·7 (−103·2 – 67·5) | 5·87 (1·04 – 33·26) | 0·046 |
| **Site** | Ndirande | 69·3 (17·0 – 88·6) | Reference | — |
|  | Zingwangwa | 37·0 (−89·5 – 79·1) | 2·05 (0·47 – 9·05) | 0·34 |
| **Blood-culture interval** | <1 year | 60·2 (−3·1 – 84·6) | Reference | — |
|  | ≥1 year | 55·8 (−37·9 – 85·8) | 1·11 (0·25 – 4·89) | 0·89 |

<sup>a</sup> Ratio of odds ratios from separate mixed-effects logistic regression models (n = 3,067 observations; 2,998 participants), each containing TCV, the subgroup indicator, and their interaction. VE = (1 − OR) × 100. Blood-culture interval = time from campaign to specimen collection.

**Table 4.** Model including all subgroup variables and vaccination-by-subgroup interaction terms simultaneously.

| **Interaction term** | **Interaction Odds ratio (95% CI)** | **p-value** |
|---|---|---|
| TCV × age ≥5 years | 0·75 (0·17, 3·24) | 0·70 |
| TCV × female | 5·47 (0·96, 31·12) | 0·055 |
| TCV × Zingwangwa | 1·99 (0·45, 8·82) | 0·37 |
| TCV × blood-culture interval ≥1 year | 1·07 (0·24, 4·75) | 0·93 |

Note: Given the sample size, these exploratory analyses are subject to small sample bias and should be interpreted with caution.

### Negative-control analysis

A non-contaminant organism other than *S*. Typhi was isolated from 23 blood culture specimens, most commonly *Streptococcus pneumoniae* (n=8), *Salmonella* Typhimurium (n=7), *Staphylococcus aureus* (n=2) and *Escherichia coli* (n=2, Table S6). Of the 234 specimens, 11 were from TCV-vaccinated children and 13 were from unvaccinated children. TCV was not associated with bacteraemia due to a non-S. Typhi pathogen (OR 0·95, 95% CI 0·43-2 ·13; corresponding VE 4·9%, 95% CI -112·9 to 57·5, p =0·90). The association remained null after adjustment.

## Discussion

In this test-negative design study embedded within prospective surveillance in Blantyre, Malawi, a single TCV dose was 58 ·8% effective (95% CI 14·5-80·1) against blood culture-confirmed typhoid in children aged 9 months to <15 years at the time of the TCV introduction campaign. Estimates were nearly identical across three complementary analytic samples and were unchanged after adjustment for age, sex, surveillance site, and time since the vaccination campaign. In sensitivity analyses restricted to documented vaccination, estimated effectiveness was 79.5% (95% CI 32·2-93·8). This estimate was broadly consistent with the protection observed in a randomised trial of Typbar-TCV conducted in the same study area. ^16^ To our knowledge, this is the first post-introduction effectiveness evaluation of TCV conducted in Malawi and the first published effectiveness study of TYPHIBEV in sub-Saharan Africa.

It is notable that in sensitivity analyses restricted to documented vaccination, estimated effectiveness was higher (79·5%) than in the primary analysis (58·8%), although the confidence intervals were overlapping. This difference may reflect exposure misclassification associated with caregiver-reported vaccination ^17^, although other explanations, including differences between participants with and without documented vaccination records and random variation arising from the small number of cases, cannot be excluded. This finding, however, highlights the importance of robust vaccine ascertainment to avoid potential bias. Taken together, the primary and sensitivity analyses support substantial protection against typhoid fever following vaccine introduction.

Our findings are consistent with the limited post-introduction evidence for TYPHIBEV and with observational studies of other TCV products. A test-negative study following TYPHIBEV introduction in Nepal reported 89% effectiveness (95% CI 65-97) among children aged 15 months to 15 years over approximately 27 months. ^12^ Unlike in Malawi, the Nepal estimate was unchanged when vaccination was restricted to documented records, despite similar proportions of documented vaccination among vaccinated participants. Differences in exposure ascertainment, campaign implementation, transmission intensity, study populations, and the small number of cases are among the factors that could account for the different point estimates between studies. Post-introduction evaluations of Typbar-TCV in Pakistan, India, and Zimbabwe have reported protective effectiveness estimates with confidence intervals overlapping that of our primary estimate (Pakistan, VE 72%, 95% CI 34– 88 ^18^; India, VE 84%, 95% CI 45-95 ^19^; Zimbabwe, VE 75%, 95% CI 1-94 ^20^). Two of these studies compared culture-confirmed typhoid cases with facility-based comparator groups, potentially reducing bias arising from differences in care-seeking behaviour: the Zimbabwe evaluation used test-negative facility controls ^20^ and study in Karachi, Pakistan, used age-matched afebrile hospital controls. Together with randomised trial evidence, these studies support TCV programmatic effectiveness and illustrate inherent uncertainty in observational estimates based on few culture-confirmed cases.

The test-negative design was well suited to this evaluation because cases and controls were drawn from children with febrile illness presenting to the same surveillance facilities, reducing bias from differences in health-care access and case ascertainment. Previous analyses of randomised trial data from Malawi and Bangladesh have shown that this design can replicate TCV efficacy estimates. ^13,14^ In the present study, concordant results across the three analytic samples and the absence of material change after covariate adjustment further support the robustness of the overall finding. TCV was reassuringly not associated with bacteraemia due to a pathogen other than S. Typhi, as expected for a negative-control outcome.

Our subgroup findings should be interpreted as exploratory. We found no evidence that effectiveness varied by age, surveillance site, or interval since the campaign, but the small number of cases and wide stratum-specific confidence intervals limited power to detect anything other than large differences. The nominally significant interaction by sex was based on only six additional vaccinated cases among females compared with males (8 of 19 females versus 2 of 18 males) and remained similar in the mutually adjusted model.

Vaccination proportions were similar by sex, both in the primary analysis incorporating documented or caregiver-reported vaccination (46·7% of males versus 47·1% of females) and after excluding participants with caregiver-reported vaccination only (34·0% versus 35·0%). Given the imprecision of the subgroup estimates, absence of a clear biological explanation, and lack of a consistent signal in TCV trials, this result is most plausibly a chance finding and requires confirmation in larger datasets. None of the other post-introduction TCV evaluation studies to date have reported differing VE estimates by sex ^12,18–21^. The TCV effectiveness study in Nepal found lower VE in children 15 months - 5 years of age (72%) compared with those aged 5-15 years (98%, p=0·026 for the difference between age groups) ^12^. In our study, the absence of effect modification by age should be interpreted as no evidence of differential effect, rather than proof of equivalent protection in all ages.

This study has several limitations. First, vaccination status was classified according to medical documentation as well as caregiver report and was therefore vulnerable to recall and exposure misclassification ^17^. The substantially higher VE estimate observed when vaccination was restricted to documented records suggest that exposure misclassification may have biased the primary estimate toward the null. Second, the sensitivity of a single blood culture for typhoid is approximately 60%, and true cases misclassified as culture-negative controls would be expected to attenuate effectiveness if misclassification were unrelated to vaccination. Liang et al., however, found that the insensitivity of blood culture had minimal effect on TND VE point estimates when fewer than 10% of cultures were positive, although false-negative results may reduce precision ^13^. With 1·2% of specimens positive for S. Typhi in the current study, we fall well below that threshold. Third, a facility-based study includes only children who sought care and had blood collected and might not represent all vaccine-eligible children in Blantyre. It is notable that receipt of TCV was documented or reported for 47% of controls compared to the campaign’s administrative coverage estimate of 79·6%. This discrepancy may reflect differences between the surveillance population and the campaign target population, inaccuracies in the administration coverage estimates, or incomplete ascertainment of vaccination in our study.

Fourth, only 37 typhoid-positive specimens were identified, limiting statistical power overall and particularly within subgroups. Fifth, the campaign occurred shortly after Cyclone Freddy, which may have affected campaign implementation and healthcare access. Resulting disruptions to communication and access might have affected coverage and the population represented in this analysis. Finally, unmeasured differences between vaccinated and unvaccinated children remain possible despite the test-negative design, negative-control analysis, and covariate adjustment. Socioeconomic status (SES) was not measured in this study, and it is possible that unvaccinated children were those with the lowest SES who were also at highest risk of typhoid illness. Likewise, the most impoverished residents of the study catchment area might be those whose risk of typhoid and healthcare seeking behaviour was most impacted by the cyclone. Lower vaccination coverage among those at highest risk of typhoid illness could bias our estimates of VE in an upward direction.

In conclusion, a single dose of TCV provided substantial protection against blood culture-confirmed typhoid under programmatic conditions in Malawian children. Effectiveness estimates produced when vaccination was confirmed by documentation were consistent with TCV efficacy measured in a randomised, controlled clinical trial in the same study area, and the lower primary estimate highlights the importance of rigorous vaccination ascertainment in post-introduction evaluations. These findings support continued TCV introduction in high-burden settings. Ongoing surveillance following vaccine introduction is needed to define the durability of protection, clarify subgroup differences, guide outbreak response, and monitor vaccine performance as S. Typhi lineages and AMR patterns evolve.

## Supporting information

MITMA Effectiveness Supplemental Appendix

## Data Availability

De identified individual participant data collected for this study, including a data dictionary defining each field in the dataset, the study protocol, statistical analysis plan and other supporting documents, will be made available through the Vivli platform upon publication of the Article. Data will be accessible to researchers whose proposed use of the data has been approved by an independent review process and who have signed a data access agreement. Data sharing will be conducted in accordance with Gates Foundation Open Access and Data Sharing Policy requirements. Data will be available from the date of publication for at least 10 years.

https://vivli.org/

## Contributions

KMN acquired funding. KMN, MBL, MAG, YL, SD, PDP, AJD, JEM, NF, LN and MYRH designed the study and developed the protocol. PDP, GDM and FM recruited participants, did clinical assessments, collected blood cultures, did laboratory testing, and collected data. SD and RW managed the data and did quality assurance. YL and JJ did the statistical analysis. YL, MBL, KMN, MAG, PDP, AJD, JEM, NF, LN, and MYRH interpreted the findings. YL and SD prepared the tables and figures. AJD, PDP, JEM, JJ, and LN drafted and revised the manuscript. MAG and JEM oversaw the study. SD and PDP accessed and verified the underlying data. All authors had full access to all the data in the study, reviewed and approved the manuscript, and had final responsibility for the decision to submit for publication.

## Data sharing

De-identified individual participant data collected for this study, including a data dictionary defining each field in the dataset, the study protocol, statistical analysis plan and other supporting documents, will be made available through the Vivli platform (https://vivli.org/) upon publication of the Article. Data will be accessible to researchers whose proposed use of the data has been approved by an independent review process and who have signed a data access agreement. Data sharing will be conducted in accordance with Gates Foundation Open Access and Data Sharing Policy requirements. Data will be available from the date of publication for at least 10 years.

## Acknowledgments

We thank the study participants and the community leaders in the study catchment areas for their participation and support. We are grateful to the Blantyre District Health Office and the health facility staff at Ndirande, Zingwangwa, and Gateway health centres, as well as the adult and paediatric departments of Queen Elizabeth Central Hospital, for their collaboration and support throughout the study.

We are grateful to the staff of the Malawi Liverpool Wellcome Research Programme (MLW) and the study team for their dedication and contributions, in particular Agatha Khwiya, Nedson Chasweka, Mark Haward, Chrissy Banda, Josophine Chilongo, Patricia Phula, Amisa Chisale, and Chancy Nyirongo. MLW is supported by a core award from Wellcome (206545/Z/17/Z). Professor Gordon is the AXA Research Professor in Vaccinology and Global Health at the Usher Institute, University of Edinburgh and was supported by a Research Professorship (NIHR300039) from the National Institute for Health and Care Research, U.K. We further thank the University of Maryland, Baltimore team, including Leslie Jamka and Fleesie Hubbard, for their support.

The Typhoid Vaccine Acceleration Consortium (TyVAC) is a partnership between the Center for Vaccine Development and Global Health at the University of Maryland School of Medicine, the Oxford Vaccine Group at the University of Oxford, and PATH, an international non-profit organization.

