## Supplementary material for "Effectiveness of typhoid conjugate vaccine among children after national introduction in Malawi: a test-negative design study": MITMA Effectiveness Supplemental Appendix

[**Table S4:** Baseline characteristics including specimens of those aged <9 months at the start of the vaccination campaign (specimen-based sample, TND-C)	7](#_Toc245913253)

### **Table S1**. Sample size calculations

| Estimated vaccine coverage among controls | Corresponding vaccine coverage among cases with OR=0·2 | Cases needed to achieve 80% power for testing  Ho: VE≤0 vs. Ha: VE>0* |
| --- | --- | --- |
| 20% | 4·76% | 61 |
| 30% | 7·90% | 40 |
| 40% | 11·77% | 30 |
| 50% | 16·67% | 25 |
| 60% | 23·08% | 22 |
| 70% | 31·82% | 20 |
| 80% | 44·44% | 22 |
| 90% | 64·29% | 30 |

The sample size and power analyses were conducted in PASS 2024 and based on the primary objective of evaluating vaccine effectiveness using a test-negative design. The required number of cases ranges from 20 to 61, depending on the vaccine coverage among controls. The sample sizes were calculated using one-sided Fisher’s exact test assuming a type I error rate of 0·025, 80% power, an anticipated vaccine effectiveness of 80% (i.e., OR=0·2) and three controls per enrolled case (unmatched). In the analysis, all eligible cases and controls were used, resulting in a control/case ratio of more than 3:1**.**

### **Table S2:** Baseline characteristics of participants (participant-based sample, TND-A)

|  | Controls (N=2,963) | Cases (N=37) | p value |
| --- | --- | --- | --- |
| Age at time of campaign, years — mean (SD) |  |  | **0·01^1^** |
|  | 4·6 (3·6) | 6·0 (3·6) |  |
|  | **n (%)** | **n (%)** |  |
| Age group |  |  | 0·05^2^ |
| <2 years | 917 (30·9) | 8 (21·6) |  |
| 2 to <5 years | 1,077 (36·3) | 9 (24·3) |  |
| 5 to <9 years | 512 (17·3) | 11 (29·7) |  |
| 9 to <15 years | 457 (15·4) | 9 (24·3) |  |
| Age ≥5 years |  |  | **0**·**01^2^** |
|  | 969 (32·7) | 20 (54·1) |  |
| Sex |  |  | 0·98^2^ |
| Female | 1476 (49·8) | 19 (51·4) |  |
| Male | 1,487 (50·2) | 18 (48·6) |  |
| Site |  |  | 0·26^2^ |
| Ndirande | 2,129 (71·9) | 23 (62·2) |  |
| Zingwangwa | 834 (28·1) | 14 (37·8) |  |
| Time interval between campaign and blood culture |  |  | 0·67^2^ |
| < 1 year | 1,825 (61·6) | 21 (56·8) |  |
| ≥1 year | 1,138 (38·4) | 16 (43·2) |  |
| Vaccination status – documented or reported |  |  | **0**·**02^2^** |
| TCV vaccinated | 1,397 (47·2) | 10 (27·0) |  |
| Vaccination status – documented only^4^ |  |  | **0**·**003^3^** |
| TCV vaccinated | 835 (34·8) | 3 (10·0) |  |
| Source of vaccination information |  |  | 0·01^3^ |
| Documented (medical record) | 835 (28·2) | 3 (8·1) |  |
| Caregiver-reported only | 562 (19·0) | 7 (18·9) |  |
| Unvaccinated | 1,566 (52·9) | 27 (73·0) |  |

Data are n (%) unless otherwise stated; ^1^p values from Mann-Whitney U test; ^2^p values from χ² test with continuity correction; ^3^p values from Fisher’s exact test

Age calculated at campaign start (15 May 2023).

TCV=typhoid conjugate vaccine.

^4^Percentages for TCV vaccinated (documented) are calculated as the proportion of children with documented vaccination out all children with documented vaccination and unvaccinated children, i.e., caregiver-reported vaccinations without documentation are excluded from that denominator

### **Table S3:** Baseline characteristics of participants (participant-based sample, TND-B)

|  | Controls (N=2,961) | Cases (N=37) | p value |
| --- | --- | --- | --- |
| Age at time of campaign, years — mean (SD) |  |  | **0·01^1^** |
|  | 4·6 (3·6) | 6·0 (3·6) |  |
|  | **n (%)** | **n (%)** |  |
| Age group |  |  | 0·06^2^ |
| <2 years | 916 (30·9) | 8 (21·6) |  |
| 2 to <5 years | 1,076 (36·3) | 9 (24·3) |  |
| 5 to <9 years | 512 (17·3) | 11 (29·7) |  |
| 9 to <15 years | 457 (15·4) | 9 (24·3) |  |
| Age ≥5 years | 969 (32·7) | 20 (54·1) | **0·01^2^** |
| Sex |  |  | 0·98^2^ |
| Female | 1,475 (49·8) | 19 (51·4) |  |
| Male | 1,486 (50·2) | 18 (48·6) |  |
| Site |  |  | 0·26^2^ |
| Ndirande | 2,129 (71·9) | 23 (62·2) |  |
| Zingwangwa | 832 (28·1) | 14 (37·8) |  |
| Time interval between campaign and blood culture |  |  | 0·67^2^ |
| < 1 year | 1,824 (61·6) | 21 (56·8) |  |
| ≥1 year | 1,137 (38·4) | 16 (43·2) |  |
| Vaccination status – documented or reported |  |  | **0·02^2^** |
| TCV vaccinated | 1,397 (47·2) | 10 (27·0) |  |
| TCV vaccinated – documented only^4^ |  |  | **0·003^3^** |
| TCV vaccinated | 835 (34·8) | 3 (10·0) |  |
| Source of vaccination information |  |  | **0**·**01^3^** |
| Documented (medical record) | 835 (28·2) | 3 (8·1) |  |
| Caregiver-reported only | 562 (19·0) | 7 (18·9) |  |
| Unvaccinated | 1,564 (52·8) | 27 (73·0) |  |

Data are n (%) unless otherwise stated; ^1^p values from Mann-Whitney U test; ^2^p values from χ² test with continuity correction; ^3^p values from Fisher’s exact test

Age calculated at campaign start (15 May 2023).

TCV=typhoid conjugate vaccine.

^4^Percentages for TCV vaccinated (documented) are calculated as the proportion of children with documented vaccination out all children with documented vaccination and unvaccinated children, i.e., caregiver-reported vaccinations without documentation are excluded from that denominator.

### **Figure S1**- Flow chart for sensitivity analysis including children vaccinated after the campaign

**6,353** passive surveillance visits with blood culture

Post-introduction period, Jun 22, 2023 – May 30, 2025

Age-ineligible at campaign start **(n=3,127)**

<9 mo or ≥15 y on May 15, 2023

Age-eligible at campaign start **(n=3,226)**

≥9 mo and <15 y on May 15, 2023

Became age-eligible after campaign **(n=1,109)**

≥9 mo and <15 y after May 15, 2023

Unknown vaccination status **(n=307)**

Known vaccination status **(n=4,028)**

Vaccinated through EPI

**(n=379)**

Vaccinated in national campaign

**(n=1,442)**

Unvaccinated

**(n=2,207)**

Excluded **(n=101)**

51 date of EPI vaccination unknown

9 vaccinated on day of blood culture

41 interval from vaccination to blood culture

1 repeat visit within 7 days, counted as 1 visit

Vaccinated through EPI **(n=278)**

2 repeat visits within 7 days, counted as 1 visit

Vaccinated **(n=1,718)**

1,124 documented on health passport

594 self-reported only

Unvaccinated **(n=2,206)**

**3,924 specimens from 3,831 unique participants**

Included in sensitivity TND analysis

### **Table S4:** Baseline characteristics including specimens of those aged <9 months at the start of the vaccination campaign (specimen-based sample, TND-C)

|  | Controls (N=3,882) | Cases (N=42) | p value |
| --- | --- | --- | --- |
| Age at time of campaign, years — mean (SD) |  |  | **<0·001^1^** |
|  | 3·8 (3·5) | 5·5 (3·6) |  |
|  | **n (%)** | **n (%)** |  |
| Age group |  |  | **0·01^2^** |
| <2 years | 1,645 (42·4) | 11 (26·2) |  |
| 2 to <5 years | 1,258 (32·4) | 11 (26·2) |  |
| 5 to <9 years | 516 (13·3) | 11 (26·2) |  |
| 9 to <15 years | 463 (11·9) | 9 (21·4) |  |
| Age ≥5 years | 979 (25·2) | 20 (47·6) | **0**·**002^2^** |
| Sex |  |  | 0·73^2^ |
| Female | 1,882 (48·5) | 22 (52·4) |  |
| Male | 2,000 (51·5) | 20 (47·6) |  |
| Site |  |  | 0·28^2^ |
| Ndirande | 2,745 (70·7) | 26 (61·9) |  |
| Zingwangwa | 1,137 (29·3) | 16 (38·1) |  |
| Time interval between campaign and blood culture |  |  | 0·46^2^ |
| < 1 year | 2,299 (59·2) | 22 (52·4) |  |
| ≥1 year | 1,583 (40·8) | 20 (47·6) |  |
| Vaccination status – documented or reported |  |  | **0·03^2^** |
| TCV vaccinated | 1,707 (44·0) | 11 (26·2) |  |
| Vaccination status – documented only^4^ |  |  | **0·004^3^** |
| TCV vaccinated | 1,120 (34·0) | 4 (11·4) |  |
| Source of vaccination information |  |  | **0·004^3^** |
| Caregiver-reported only | 587 (15·1) | 7 (16·7) |  |
| Documented (medical record) | 1,120 (28·9) | 4 (9·5) |  |
| Unvaccinated | 2,175 (56·0) | 31 (73·8) |  |

Data are n (%) unless otherwise stated; ^1^p values from Mann-Whitney U test; ^2^p values from χ^2^ test with continuity correction; ^3^p values from Fisher’s exact test, ^4^Percentages for TCV vaccinated (documented) are calculated as the proportion of specimens from children with documented vaccination out of specimens from all children with documented vaccination and unvaccinated children, i.e., caregiver-reported vaccinations without documentation are excluded from that denominator.

Age calculated as of the first day of the campaign (15 May 2023), or as of the illness episode for the specimens from children who became age-eligible after the campaign.

TCV=typhoid conjugate vaccine.

### **Table S5**. Participant characteristics by sex (participant-based sample, TND-B).

|  | **Male (N=1,504)** | **Female (N=1,494)** | **Total (N=2,998)** | **p value** |
| --- | --- | --- | --- | --- |
| **Age at time of campaign, years — mean (SD)** | 4·6 (3·7) | 4·5 (3·6) | 4·6 (3·6) | 0·67^1^ |
|  | **n (%)** | **n (%)** | **n (%)** |  |
| **Age group** |  |  |  | 0·67^2^ |
| **<2 years** | 460 (30·6) | 464 (31·1) | 924 (30·8) |  |
| **2 to <5 years** | 540 (35·9) | 545 (36·5) | 1,085 (36·2) |  |
| **5 to <9 years** | 258 (17·2) | 265 (17·7) | 523 (17·4) |  |
| **9 to <15 years** | 246 (16·4) | 220 (14·7) | 466 (15·5) |  |
| **Age ≥5 years** | 504 (33·5) | 485 (32·5) | 989 (33·0) | 0·57^2^ |
| **Site** |  |  |  | 0·29^2^ |
| Ndirande | 1,093 (72·7) | 1,059 (70·9) | 2,152 (71·8) |  |
| Zingwangwa | 411 (27·3) | 435 (29·1) | 846 (28·2) |  |
| **Time from campaign to blood culture, days — mean (SD)** | 320·6 (173·8) | 329·2 (176·0) | 324·9 (174·9) | 0·21^1^ |
| **Time interval between campaign and blood culture** |  |  |  | 0·30^2^ |
| < 1 year | 940 (62·5) | 905 (60·6) | 1,845 (61·5) |  |
| ≥1 year | 564 (37·5) | 589 (39·4) | 1,153 (38·5) |  |
| **Vaccination status** |  |  |  |  |
| TCV vaccinated (documented or reported) | 703 (46·7) | 704 (47·1) | 1,407 (46·9) | 0·86^2^ |
| TCV vaccinated (documented)^4^ | 412 (34·0) | 426 (35·0) | 838 (34·5) | 0·61^2^ |
| **Source of vaccination information** |  |  |  | 0·75^2^ |
| Documented (medical record) | 412 (27·4) | 426 (28·5) | 838 (28·0) |  |
| Caregiver-reported only | 291 (19·3) | 278 (18·6) | 569 (19·0) |  |
| Unvaccinated | 801 (53·3) | 790 (52·9) | 1,591 (53·1) |  |
| **Blood culture result** |  |  |  |  |
| *S*. Typhi isolated (case) | 18 (1·2) | 19 (1·3) | 37 (1·2) | 0·85^2^ |
| Other non-contaminant organism isolated | 15 (1·0) | 9 (0·6) | 24 (0·8) | 0·23^2^ |
| **Blood cultures per participant** |  |  |  | 0·67^3^ |
| 1 | 1,472 (97·9) | 1,458 (97·6) | 2,930 (97·7) |  |
| 2 | 32 (2·1) | 35 (2·3) | 67 (2·2) |  |
| 3 | 0 (0) | 1 (0·07) | 1 (0·03) |  |

Data are n (%) unless otherwise stated; ^1^p values from Mann-Whitney U test; ^2^p values from χ^2^ test ; ^3^p values from Fisher’s exact test

Age calculated as of the first day of the campaign (15 May 2023). ^4^Percentages for TCV vaccinated (documented) are of participants with documented vaccination status or no vaccination (n=1,213 male, 1,216 female, 2,429 total); caregiver-reported vaccinations are excluded from that denominator.

TCV=typhoid conjugate vaccine.

### **Table S6**. Non-contaminant organisms isolated from blood culture specimens other than *Salmonella* Typhi

| **Organism** | **Specimen count** |
| --- | --- |
| *Streptococcus pneumoniae* | 8 |
| *Salmonella* Typhimurium | 7 |
| *Staphylococcus aureus* | 2 |
| *Escherichia coli* | 2 |
| *Salmonella* Enteritidis | 1 |
| *Enterobacter cloacae and E. coli* | 1 |
| Group A *Streptococcus* *pyogenes* | 1 |
| α-haemolytic streptococcus | 1 |
| Total | 23 |
